# Racial and ethnic variation in exposure to community violence in the year before birth across California from 2007-2018

**DOI:** 10.64898/2026.11.30.26368785

**Authors:** Caitlin Chan, Shelley Jung, Mahasin Mujahid, William Dow, Jennifer Ahern

## Abstract

Racial disparities in violence exposure during pregnancy reflect differential conditions of adversity at birth that drive disparities in health across the life course. Racial variation in exposure to chronic community violence may reflect structural processes, while variation in exposure to acute community violence may reflect transient circumstances more amenable to targeted intervention.

This study examines trends in acute versus chronic community violence exposure over time in a population cohort of birthing individuals in California from 2007-2018, stratified by race and ethnicity. Exposure to community violence was defined as the sum of monthly rates of violence over the twelve months prior to delivery, in the zip code (ZCTA) of residence, for each birth. Monthly violence rates were calculated by aggregating fatal and non-fatal assault injuries from statewide hospital and death records for each ZCTA, with monthly population counts from the Census used as rate denominators. Using ARIMA time series modeling, we predicted 12-month rolling averages per month. Chronic violence exposure was defined as the sum of monthly rates of predicted violence and acute violence was defined as the sum of the positive monthly residuals over the same time period. Summed rates are reported as incidents per 100,000 residents.

Across 5,797,195 births, average exposure to community violence in the twelve months before birth was 390 incidents per 100,000 residents. Stratified by acute and chronic exposure, average chronic exposure was 389, while acute exposure was 27.4, or 7% the magnitude of total exposure. Racial disparities in exposure were stable across the twelve-year study period. Black birthing individuals’ average exposure to community violence was 577, nearly twice as high as Whites and Asians, who experienced the lowest average exposures of 321 and 292.

Racial and ethnic disparities in community violence exposure in pregnancy reveal stable racial hierarchy as a structural reality driving intergenerational inequities in violence exposure in California. Furthermore, the small magnitude of acute violence exposure relative to chronic violence suggests that studies focused on within-system variation in violence exposure may have limited utility in generating evidence to address primary exposure to community violence.

## 3.1 Background

Exposure to community violence has potential health effects on all community residents, and during pregnancy, this exposure may be a root cause of morbidity across the life course. A large body of research indicates that intergenerational transmission of trauma happens through the embodiment of traumatic stress in pregnancy and maternal and infant epigenetic, behavioral, physiological, and community responses that produce downstream health outcomes within individuals, families, and across communities^1–11^. In the United States, pregnant individuals are exposed to a disproportionately high level of community violence compared to other high-income countries, with substantial variation across racialized experiences. Structural disparities in exposure to community violence at birth reflect systemic processes of social hierarchy and resource allocation that impact lifelong health outcomes. Existing literature has connected exposure to community violence to racial disparities in the development of maternal and infant health outcomes, including Black severe maternal morbidity (SMM) and lower birth weight^2,12–16^. Racial disparities exist both in disproportionate exposure as well as disproportionate impact of exposure due to racialized processes of embodiment.

Importantly, structural violence in the United States functions largely through the mechanism of community segregation. Ruth Wilson Gilmore introduced the concept of “organized abandonment under racial capitalism,” by which relationships of extraction across a spectrum of mechanisms starkly concentrate wealth and adversity across racially segregated communities. Mechanisms of extraction include voter disenfranchisement, redlining, privatization of the commons, defunding of public services, and environmental deregulation. The concentrated conditions of deprivation in certain communities produce resource scarcity and the conditions for conflict and violence to escalate. Interpersonal violence can be understood as the escalation of conflict over power, resources, and well-being within this structure. The concentration, severity, and forms of violence (state, carceral, domestic, racial, gender-based, etc.) within society illuminate the organizing logic of social hierarchy that connects global systems with individual interactions, and historical causes with modern day impacts. The evolution over time of these relationships of oppression of minoritized communities within the present-day United States can best be articulated through a dialectical theoretical framework.

### Theoretical framework

Dialectical materialism examines social processes holistically, as integrated and living functioning ecosystems, with layered, contradictory, cyclical, and dynamic internal processes. Dialectical frameworks center material conflicts in dynamic systems to understand what ruptures in the existing system may occur. A unique advantage of the dialectical materialist framework is that it addresses historical variation in rates of change during stable versus volatile periods of society. It differentiates between quantitative changes that are subordinate to structural forces, and are eventually absorbed into the existing system, and qualitative changes that escalate and puncture the existing equilibrium, bringing transformation and instability until a new equilibrium is reached. In the context of structural violence, the change from de jure Jim Crow segregation to de facto modern segregation represents a quantitative change, as both forms of segregation exist within a still functioning legal and cultural system of structural violence predicated on racial hierarchy^17–20^. This system promises the White working class relative protection from the hyperexploitation experienced predominantly by the Black community, ensuring its continued consent and enforcement of carceral systems across evolving mechanisms^21^.

The dialectical materialist theoretical framework postulates that the prevalence and distribution of violence in a society are patterned by material systems of governance which are introduced and evolve in stages over decades or centuries. These material systems dictate resource accumulation and redistribution and are reinforced by institutional and cultural norms.

### Community violence as a system

While many studies have described variation in community violence across geographic, racial, or temporal dimensions and associations with health^22–25^, few have considered the distribution of individual exposure to community violence and how it varies by these same dimensions. This descriptive study presents the distribution of exposure to community violence for the complete population of over five million birthing individuals in California from 2007-2018, stratified by race and ethnicity. Given the size, long study period, completeness, and granularity of our study data, we examine disparities in exposure to community violence as components of an active and recursive racialized system that establishes inequitable social conditions from birth.

We define chronic violence exposure for birthing individuals based on predicted rates of community violence using an autoregressive time series model and examine differential exposure to community violence by race and ethnicity. Racialized trends in chronic violence over the study period reflect systemic patterns of structural violence.

We further examine acute violence exposure experienced by birthing individuals based on stochastic variation of observed rates from the predicted rates in their residential communities. Acute community violence has been used as a time-varying violence exposure for within-community studies of the effects of exposure to violence^2,16,26,27^. The advantage of utilizing acute violence exposure as a measure of community violence exposure is that a within-community study design allows for strong control of confounding by drivers of chronic community violence, improving identifiability of causal effects. However, given that structural violence is largely enforced by community segregation, the portion of community violence exposure that varies within neighborhoods may be a relatively small percentage of total community violence exposure. We thus compare the magnitude of acute violence exposure to chronic violence exposure to measure the portion of community violence exposure that within-community studies can leverage.

The racial diversity of California, long study period, population size, and robust data sources of this study allow for an encompassing perspective on the racialized structure of exposure to community violence in pregnancy and at birth.

## 3.2 Methods

### Study population

The study cohort consists of all California births with a delivery date between 2007 and 2018. Birth data were drawn from the Linked Birth Cohort File (LBCF)^28^, a longitudinal birth cohort combining hospital discharge data and vital records from the Department of Health Care Access and Information (HCAI), California Department of Public Health, and Center for Health Statistics and Informatics. Birth data were linked to community violence by ZIP Code Tabulation Area (ZCTA) of residency. Of 6,091,222 records over the period of our study, we excluded 43,748 with non-residential ZCTAs, 2465 in ZCTAs outside of California, and 112,583 from ZCTAs smaller than 5000 residents, for which violence rates could not be calculated. We excluded 3267 records with gestational age over 44 weeks (308 days) or under 20 weeks (154 days) as these were likely erroneous. Of the remaining 5,929,159 births, 131,964 (2.2%) missing any of our variables were dropped, leaving 5,797,195 births in our final cohort.

### Total community violence exposure

Total exposure to community violence was defined as the rate of interpersonal violence in the ZCTA of residence in the 12 months prior to delivery for each birth. To calculate rates, we extracted fatal and non-fatal assault injury records aggregated at the ZCTA-level from the Patient Discharge Data (PDD) and Emergency Department (ED records) of statewide hospital data, and death records. Appendix Table 1 presents the relevant ICD codes. To avoid double-counting records, ED records resulting in same-hospital admissions were removed, leaving only the eventual PDD record. ED visits and hospitalizations that ended in patient death and a death record were also excluded.

**Table 1.** Descriptive statistics of community violence exposure rates per 100,000 residents among California births from 2007-2018.

|  | Full cohort (n=5,797,195) | Hispanic (n=2,926,520) | White (n=1,583,451) | Asian (n=806,066) | Black (n=309,988) | Multiracial/ Other (n=128,894) | Hawaiian/ Pacific Islander (n=25,003) | American Indian/ Alaska Native (n=17,273) |
|  | Mean (SD) or % |  |  |  |  |  |  |  |
|---|---|---|---|---|---|---|---|---|
| Total violence | 390 (262.3) | 433 (251) | 321 (234) | 292 (243) | 577 (333) | 398 (285) | 448 (293) | 459 (291) |
| Chronic violence | 389 (256.9) | 432 (245) | 320 (229) | 292 (239) | 574 (326) | 396 (280) | 447 (286) | 456 (284) |
| Acute violence | 1.08 (36.00) | 1.26 (36.7) | 0.83 (35.3) | -0.32 (30.9) | 3.99 (42.5) | 1.55 (37.6) | 1.55 (37.4) | 3.52 (45.0) |
| Acute violence (positive residuals) | 27.4 (26.4) | 28.2 (26.3) | 26.8 (26.0) | 22.9 (23.5) | 33.2 (31.5) | 28.5 (27.8) | 28.8 (27.9) | 34.4 (33.2) |
| Acute violence (negative residuals) | -25.0 (22.9) | -25.9 (23.4) | -24.5 (22.5) | -21.4 (19.8) | -28.7 (26.6) | -25.7 (24.1) | -25.8 (23.0) | -30.3 (29.1) |
| Mean excess acute violence exposure (positive residuals) as proportion of total violence exposure | 7.0% | 6.5% | 8.3% | 7.8% | 5.8% | 7.2% | 6.4% | 7.5% |
| SD acute violence as proportion of total violence SD | 13.7% | 14.6% | 15.1% | 12.7% | 12.8% | 13.2% | 12.8% | 15.5% |

These data on interpersonal violence were aggregated as monthly counts by ZCTA, with corresponding monthly population counts for the ZCTA drawn from the United States Census Bureau used as rate denominators. Monthly rates per 100,000 residents for the ZCTA of residency were summed for the twelve months prior to delivery for each birth, with partial-months weighted by number of days of the exposure period within those months.

### Chronic violence exposure

Chronic violence exposure was defined as the rate of predicted interpersonal violence in the ZCTA of residency in the 12 months prior to delivery for each birth. We fit an autoregressive integrated moving average (ARIMA) model on the monthly community violence rates within each ZCTA to get 12-month rolling averages of predicted violence for each month^29^.

The ARIMA model predicts each monthly rate based on past values (autoregressive parameters) and past error values (moving average parameters). If differencing is required to remove trends or seasonality in mean values to reach a stationary series, the model is integrated. First-order differencing can be specified as follows:

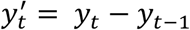

Where the differenced series represents the change between consecutive observations in the original series. Differencing can be extended to the second order or higher if required to achieve stationarity. The standard equation for the ARIMA model is as follows:

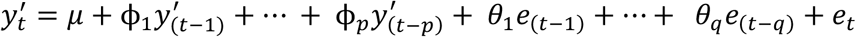

Where *y*_t_^′^ is the differenced series, *μ* is the mean of *y*_t_^′^ , and the remaining predictors represent polynomials **φ** and *θ* of order p and q of lagged values of *y*_t_^′^ and lagged error terms, respectively. This model can be referred to as an ARIMA(p,d,q) where p is the order of the autoregressive parameters, d is the degree of differencing, and q is the order of the moving average parameters. We used the function *auto.arima* in the R package *forecast*^30^, which picks the order of differencing using a unit root test, and a stepwise algorithm to pick the model orders p and q. Model coefficients were estimated using maximum likelihood.

Predicted rates from the ARIMA model representing monthly chronic violence values were summed for the 12 months prior to delivery for each birth, with partial-months weighted by number of days of the exposure period within those months.

### Acute violence exposure

Acute violence exposure was defined based on the rates of stochastic variation of observed monthly rates of violence from predicted rates of chronic violence in the ZCTA of residence in the 12 months prior to delivery for each birth. We summed monthly residuals of the ARIMA models for the ZCTA of residency for the twelve months prior to delivery for each birth, with partial-months weighted by number of days of the exposure period within those months.

Figure 1 presents plots of ARIMA predicted values for several ZCTAs over the study period to illustrate the data used to calculate exposures for birthing individuals. Total community violence is represented by the observed values, chronic violence by the predicted values, and acute violence by the residuals. Figure 2 diagrams the linkage of total, chronic, and acute violence values to the twelve-month exposure period of interest for each individual pregnancy.

**Figure 1.**
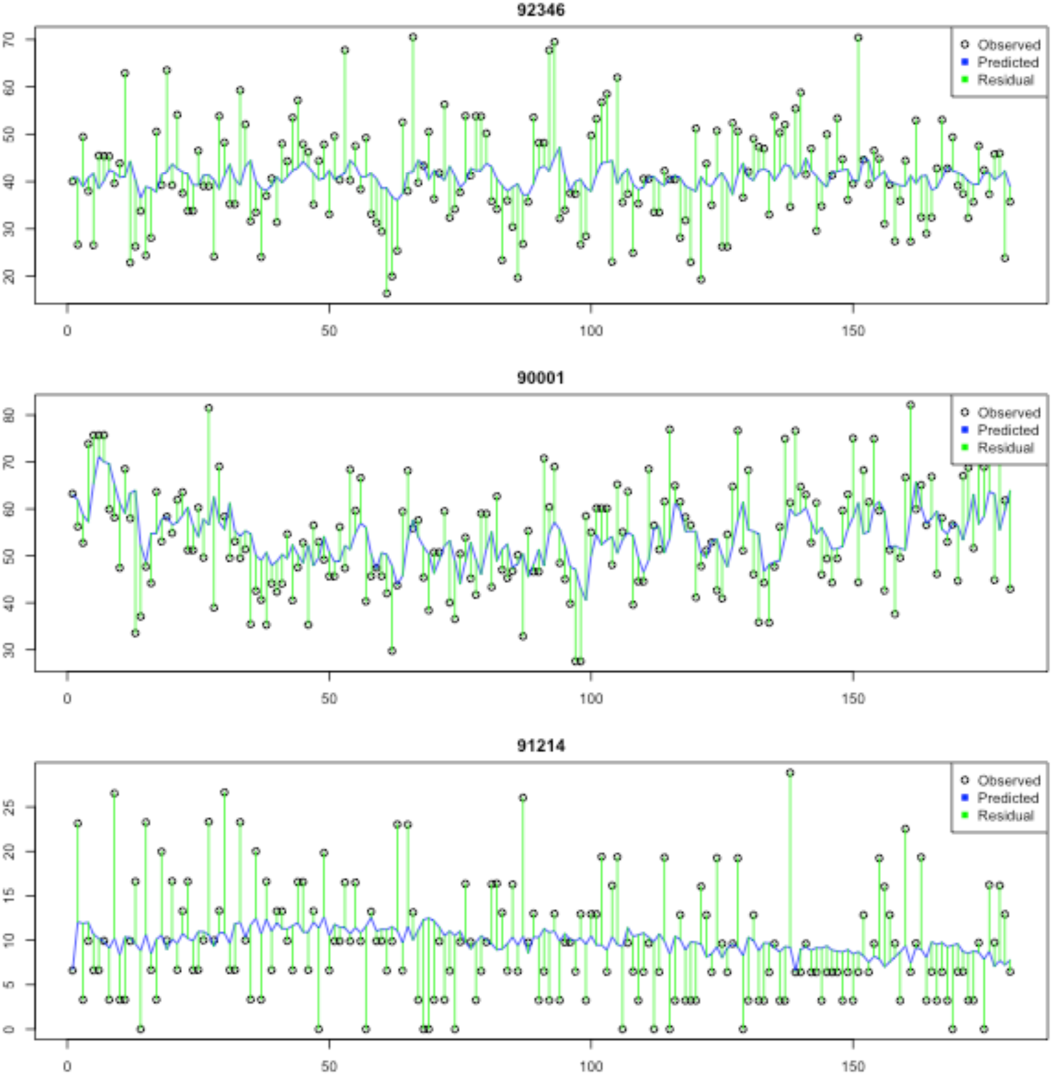
Predicted monthly rates of violence from ARIMA models for three ZCTAs

**Figure 2.**
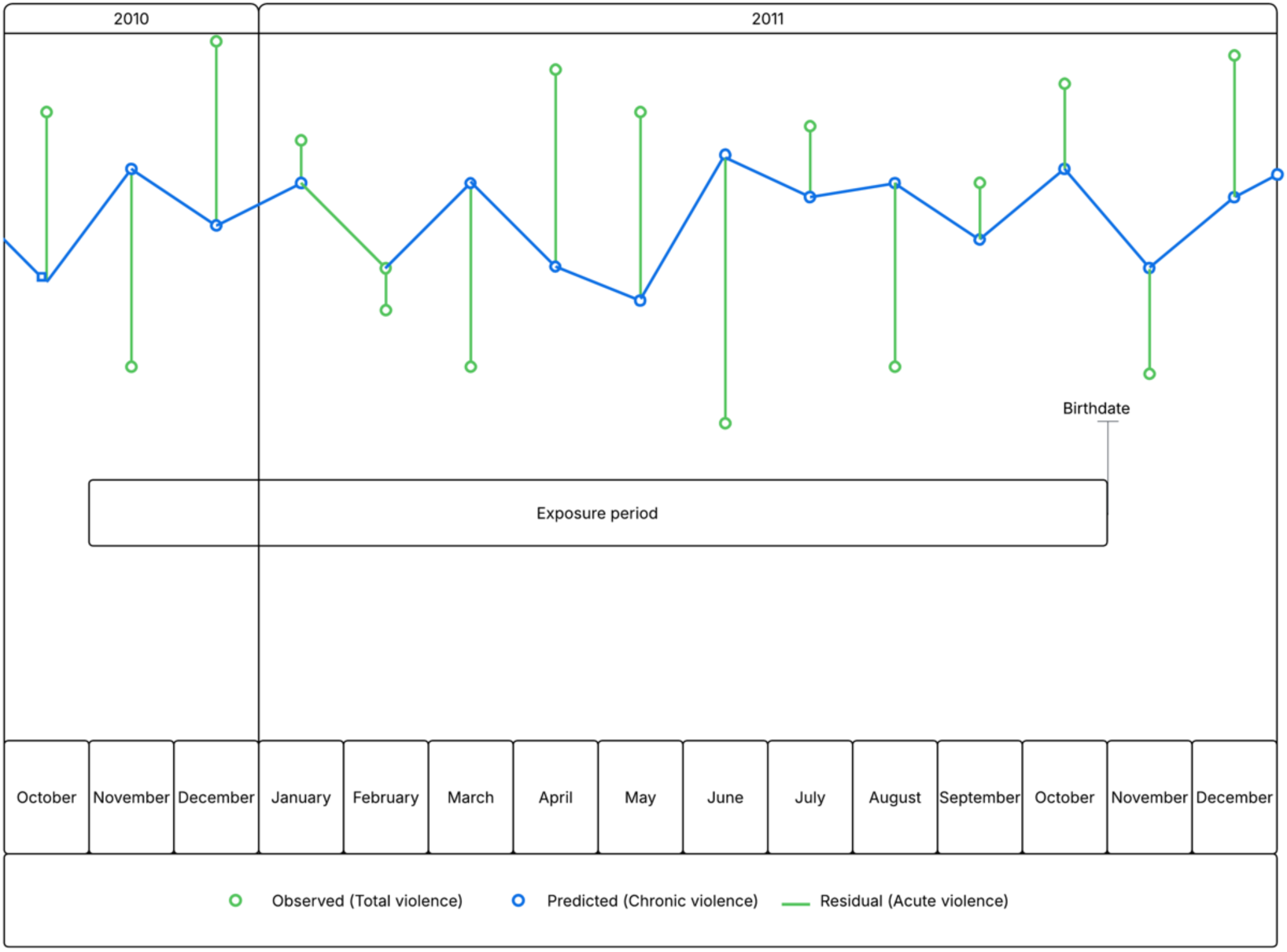
Assignment of chronic, acute, and total violence rates to exposure period for a pregnancy with birthdate November 2, 2011

### Race and ethnicity

We used classifications from the Vital Statistics Birth Cohort File (VS BCF) to categorize subgroups by race and ethnicity. Birthing individuals were classified by ethnicity as Hispanic, or non-Hispanic. Non-Hispanic racial classifications included Black, White, Asian, Hawaiian/Pacific Islander, American Indian/Alaska Native, and Multiracial or Other.

### Statistical Analysis

We plotted average rates of exposure over time by birth year and month of total violence, chronic violence, and acute violence. Plots were stratified by race and ethnicity. Because acute violence residuals are centered around zero, we plotted the averages of observations with positive residuals and negative residuals separately, to capture their average deviation from chronic violence values.

Data cleaning and analyses were conducted in SAS v9.4 and RStudio v2023.06.2+561.

## 3.3 Results

Table 1 presents descriptive statistics of our study cohort. The study cohort was majority Hispanic (50.5%), followed by substantial White (27.3%), Asian (13.9%) and Black (5.3%) minorities. Multiracial/Other, Hawaiian/Pacific Islander, and Native American/Alaska Native individuals totaled less than 3% of the study population. Rates are presented as number of incidents per 100,000 residents. On average, residents experienced cumulative exposure to 390 incidents of community violence per 100,000 residents in the twelve months prior to birth. The mean 12-month cumulative exposure to chronic violence was 389 and to acute violence was 1. Average cumulative exposure to excess acute violence above the chronic violence average was 27.4, while acute violence exposure below the chronic violence average was -25.0. The magnitude of cumulative acute violence exposure was approximately 7% of the magnitude of average total exposure to community violence. The standard deviation of the distribution of acute violence exposure was 13.7% of the standard deviation of total violence exposure. Exposure rates varied by race and ethnicity, with Black individuals experiencing the highest 12-month exposure to total community violence, chronic violence, and acute violence of 577, 574, and 3.99, respectively. American Indian/Alaska Native individuals experienced the highest levels of variability in exposure over time, or the largest absolute values of positive and negative acute violence residuals, with average cumulative exposure of 34.4 and -30.3, respectively. This high variability may reflect a small sample size relative to other subgroups.

Figures 3A-3C present separate plots of time trends of total community violence exposure, chronic violence exposure, and acute violence exposure over time, for the overall population and by race and ethnicity.

**Figures 3.**
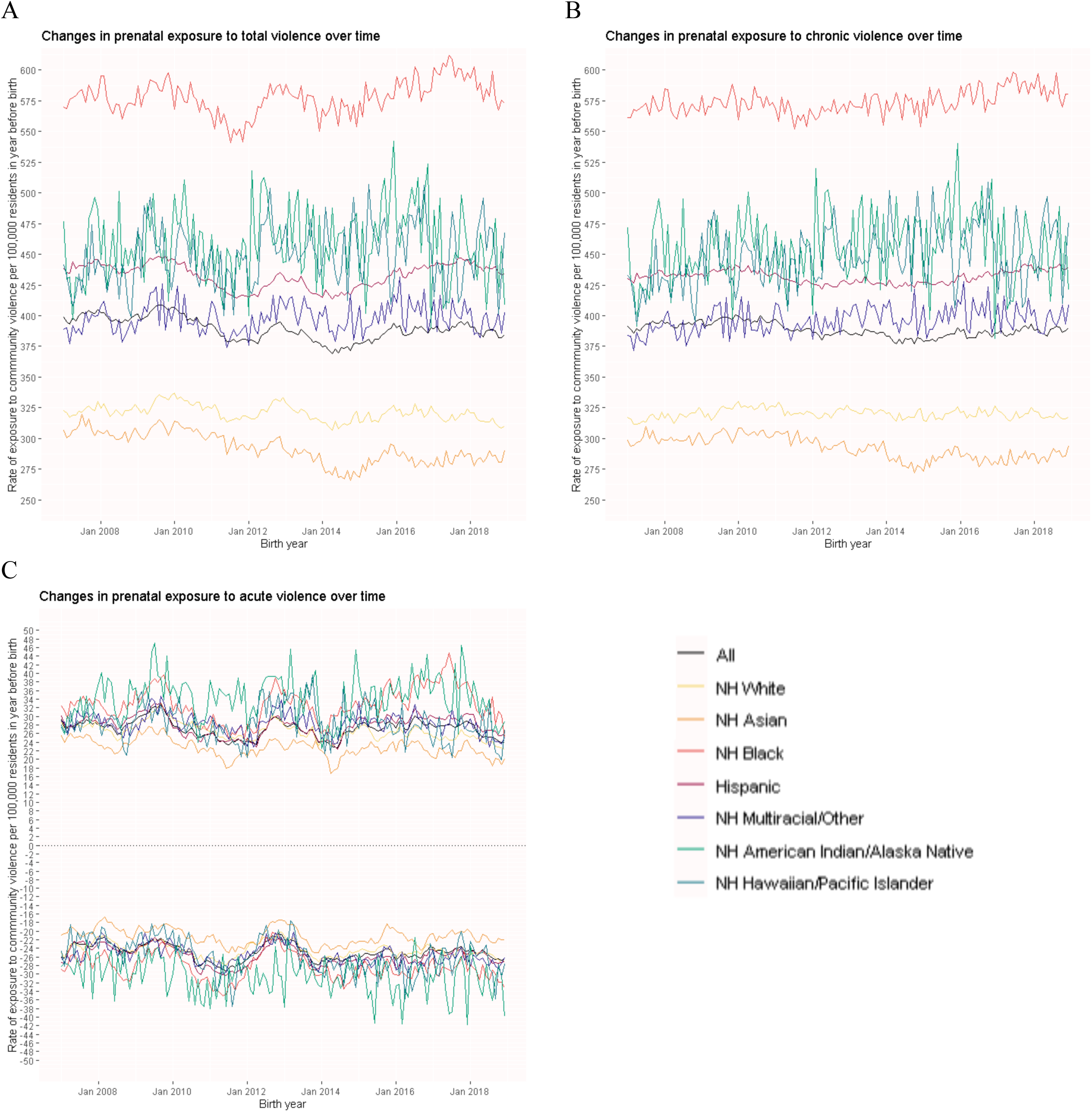
**A-3.3C** Total, chronic, and acute violence time trends by race and ethnicity

Prenatal exposure to total, chronic, and acute community violence were largely stable over the twelve-year study period, across each race and ethnicity and for the whole population.

Racial disparities in exposure to total and chronic community violence and at birth were consistent and stable across all groups. Total violence exposure across racial and ethnic groups showed synchronous fluctuations over time, with higher exposure levels around 2007, 2009, and 2012, and lower around 2008, 2011, and 2014, following a roughly two-year cycle.

Black individuals had the highest levels of exposure to total community violence in pregnancy and at birth, roughly twice as high as exposure of Asian individuals, the cohort with the lowest average cumulative exposure. Both White and Asian cohorts experienced far lower exposure to community violence than the population average, while the Hispanic, Native American/Alaska Native, and Hawaiian/Pacific Islander cohorts had higher exposure than the population average. Within the Asian cohort, there was a gradual and sustained drop in neighborhood violence exposure over the study period from over 300 incidents per 100,000 residents to roughly 275 incidents per 100,000 that was not seen in other racial and ethnic groups.

Exposure to acute violence was similar across racial and ethnic groups, although some racial inequities persisted, even in a measure that was isolated from chronic violence exposure and structural drivers. Black and Native American/Alaska Native individuals experienced the highest variability in acute violence exposure, while the Asian cohort experienced the smallest fluctuations in exposure over time.

Figure 4 presents the time trends of chronic violence and acute violence from Figures 3B and 3C jointly. Chronic violence exposure was substantially higher than acute violence exposure, across all groups.

**Figure 4.**
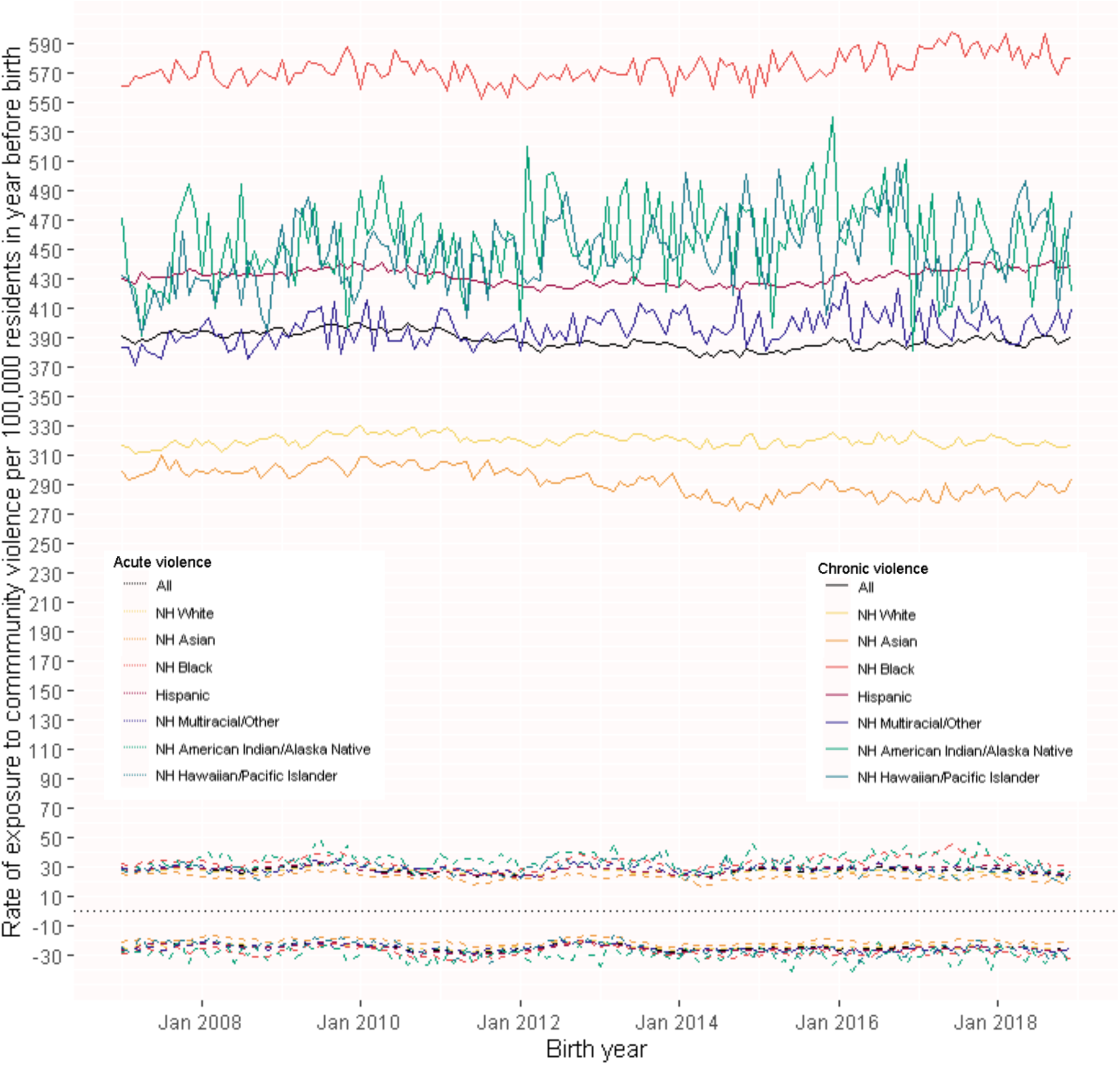
Time trends in exposure to acute and chronic violence over time, by race and ethnicity

## 3.4 Discussion

### Key findings in context

This study examines the structure of neighborhood violence exposure experienced by birthing persons in California over a period of twelve years and finds evidence of an entrenched and stable pattern of racial inequity in the neighborhood conditions of pregnancy and birth.

Exposure to neighborhood violence is substantially higher than average for Black birthing individuals, and substantially lower than average for White and Asian individuals. These rates changed little over the course of the study period, although the Asian cohort did see a gradual and sustained drop in exposure over the twelve-year study period.

A roughly biyearly pattern of small and synchronous fluctuations in total violence exposure across all racial and ethnic groups has two key implications. Firstly, it suggests that when reductions occur in total violence exposure, the improvements are distributed across race and ethnicity. It also suggests the possibility of a self-corrective systemic mechanism that limits reductions in total neighborhood violence exposure over time. Additionally, we found some evidence that a pattern of racial inequities in chronic violence persisted to a degree as a pattern in the narrower measure of acute violence. This similarity in pattern across different scales of exposure is suggestive of Nancy Krieger’s hypothesis that the social production of disease is produced and reproduced through a fractal structure^31^.

The resilience of racial and ethnic disparities in community violence exposure as structural conditions present at birth, particularly the stark pattern of adversity faced by Black birthing individuals in our study, contrasts with a perception of California as a relatively egalitarian multiracial democracy within the broader context of the United States during the study period. A dialectical interpretation of the stable racialized variation in exposure rates in our cohort might identify the limited improvements to these inequities over time as a contradiction to the expectations of racial justice from increased Black and multiracial political representation during the presidency of Barack Obama during the study period, which mobilized a historically broad coalition of supporters to electoral politics on the promise of hope and change through reform within a structurally unjust system. The development of this contradiction would explain the emergence of the Black Lives Matter movement during this era, which attempted, but failed, to enact qualitative change to a racial caste system to reconcile the lived experiences of minoritized communities with the purported ideals of a democratic, multiracial society. Our study provides empirical support that the models and strategies to address racism during the study period did not translate to a rebalancing of political power and structural conditions driving inequitable neighborhood conditions at birth. The efforts to address Black disenfranchisement in this period were primarily directed towards influencing individual policymakers and processes contained by judicial, legislative, and institutional systems captured by racial capitalism.

Furthermore, we found that the magnitude of acute violence exposure, defined by mean value and standard deviation, represented a small percentage of the total level of exposure to community violence. Thus, community violence exposure is largely chronic and predictable.

This finding has important implications for quantitative research on violence, and social epidemiology more broadly.

### Epistemological relevance

Causal inference methods have advanced in recent years, driving the field of epidemiology to prioritize analyses with strong causal evidence by isolating variation in exposure across exchangeable populations ^32,33^. Our study finds that, among the complete birthing population of California over more than a decade, the range of acute violence exposure relative to chronic violence exposure is small. This difference in magnitude of chronic violence compared with acute violence highlights an epistemological limitation to causal inference as a framework for evidence generation in the context of systemic drivers of population health. As structural drivers of inequities in population health distributions become more stable and entrenched, the similarity of exposed and unexposed populations within this entrenched system inevitably shrinks. That is, the data support for counterfactual exposure distributions reduces as structural inequities worsen and exposure assignment becomes highly predictable. Studies that fail to consider that a lack of exchangeable groups is a result of larger structural processes might also fail to acknowledge that observed variation may itself be a systemic feature of larger structural forces. Causal mechanisms discovered based on evidence from within-system variability are not likely to generate knowledge on structural interventions and interventions capable of transforming the larger system producing stable inequities in the first place. Clinical, policy, and individual-level interventions are typically subordinate to larger structural forces^17,34,35^, reflecting quantitative rather than qualitative change under the dialectical materialist framework. Under standard assumptions prioritized in causal inference frameworks, structural processes may be mischaracterized as fixed background conditions or simply deprioritized as a target of examination. Our findings highlight that studies examining acute violence exposure for stronger causal identification are doing so at the expense of leaving unexamined most of the variation in violence exposure. They are also not examining the violence exposures that are driven by structural forces and thus may not be well positioned to inform interventions that would address those structural drivers of violence that are probably necessary to generate sustained reductions in violence exposure.

### Existing literature

This study contributes to the literature on neighborhood violence exposure with several novel findings. This appears to be the first study to quantify the structural nature of population-level acute, chronic, and total community violence exposure that is experienced during pregnancy and at birth over an extensive number of years and for several racial and ethnic minority groups represented in our study population. Our findings align with previous research showing that racial inequities in exposure to violence are largely structural and intergenerational^36–38^. A recent study by Liu et al^39^ found entrenched racial inequities in direct violent victimization of girls and women in California from 2005 to 2022, mirroring the pattern of stable racial inequities in indirect exposure to violence presented in this study. In 2019, Rowe et al found similar trends of racial inequity in nonfatal assault injuries across California from 2005 to 2015. A 2022 study by Kravitz-Wirtz et al examined community exposure to gun violence in the Fragile Families birth cohort across 16 cities in the United States and found similar racial inequities, largely driven by structural community variation^23^.

### Strengths & Limitations

Our study benefits from several strengths. The scope of the study data, encompassing near-complete hospital data for the State of California over an extensive period of time, allowed for a structural population-level analysis of community violence exposure that would not be possible with smaller or non-representative study cohorts. These data provide a comprehensive view of neighborhood conditions of violence at birth, allowing for a detailed examination of the systemic nature of violence exposure.

Nonetheless, this study faced several limitations. Firstly, pregnancies were linked to ZCTAs by address of residence from the delivery record. There may be misclassification of exposure of individuals who moved addresses in the year before delivery. Secondly, our definition of neighborhood by a fixed geographic unit of ZCTA ignores spillover exposure across ZCTA borders as well as within-ZCTA variation in exposure. Thirdly, our data only include incidents of non-fatal assaults that lead to a hospital visit (emergency or inpatient). A 2024 report from the US Department of Justice found that less than half of assault injuries were treated, and that only 60% of those injuries were treated in a medical facility^40^. Lastly, the racial and ethnic categories included in our analysis may mask substantial social, historical, economic, and demographic heterogeneity of ethnic groups within these broad classifications^41–43^.

### Conclusions

This study characterizes the scale of structural processes driving violence exposure experienced by birthing individuals across the population of California, and the racialized nature of this system. Our findings reveal that the conditions of violence exposure at birth are starkly different across racial and ethnic communities, and that no discernible progress was made in the reduction of exposure to community violence of birthing individuals from 2007-2018. We present these results as an urgent call to examine public health violence prevention efforts and consider whether frameworks that center the interrelatedness of communities across the distribution of community violence would add insight into changes that would be necessary to achieve violence reductions.

A systematic approach to examining the causes of population violence distributions must have a goal of examining the scope and duration of exposures and interventions as forces that are introduced to an active system resistant to change. Causal inference in the field of violence epidemiology may necessitate the development of methodologies that model system-level reactions to public health interventions that limit the scale and permanence of change. Further, population research on violence, particularly research on interpersonal violence, could benefit from a closer examination of the interrelatedness of conditions across low and high violence communities. Conditions of low violence within some communities can be produced by exclusionary, carceral, and racist public health mechanisms that produce high downstream violence in other communities. Examples such as street sweeps of unhoused communities or involuntary psychiatric holds, sometimes paired with minimal follow-up care and presented as harm reduction interventions, would not be scalable to achieve lowered rates of violence across the population, and may forestall development towards more challenging but sustainable structural alternatives. Finally, developing hypotheses about the quantitative or qualitative nature of public health interventions through a dialectical lens may support long term success, as qualitative changes are the only ones which fundamentally shift population health distributions.

## Data Availability

The linked dataset used in this analysis is not publicly available; however, the birth and hospital discharge data used to create this dataset are available upon request for research projects from the California Department of Public Health, Center for Health Statistics and Informatics, and from the California Department of Health Care Access and Information.

## 3.5 Supplemental Materials

**Appendix Table 3.1.** ICD codes.

| Variable | ICD-9 codes | ICD-10 codes |
|---|---|---|
| Violence | E960 - E968, E970 – E976 | X92-X99, Y00-Y04, Y07-Y09, Y35 (with “A” or “D” in the 7th digit, except for Y07 and Y09, which don’t specify a 7th digit)<br>T36-T65, T71 (with a “3” in the 5th or 6th digit) |

